# Understanding Immigrants’ Cancer Mortality Advantage: The Contributions of Health Insurance and Age at Diagnosis in the United States

**DOI:** 10.64898/2026.12.09.26370102

**Authors:** Eslam Abousamra, Mustafa Hussein

## Abstract

**Introduction:** Immigrants in the United States (US) have lower cancer mortality than their US-born counterparts. Yet the mechanisms underlying this “advantage” remain poorly understood. Immigrants, particularly non-citizens, often face structural socioeconomic disadvantage, including high rates of poverty, uninsurance, and limited access to care. To what extent does such disadvantage shape their cancer survival?

**Methods:** We analyzed 2000–2018 National Health Interview Survey (NHIS) data linked to the National Death Index (NDI) for 525,056 US-born, naturalized citizen, and non-citizen adults, followed for a median of 9.25 years. We modeled cancer-specific mortality using Poisson regression and conducted pairwise econometric decompositions partitioning the immigrant-US-born mortality gaps into differential exposure and differential risk components for age at cancer diagnosis and insurance coverage.

**Results:** Cancer mortality was highest among US-born adults (2.77 per 1,000 person-years [PYs]), followed by naturalized citizens (2.08) and non-citizens (0.97). Lower propensities of cancer diagnosis at all ages among non-citizens accounted for 11.46% of their lower mortality relative to US-born counterparts. Non-citizens were also far more likely to be uninsured (46.3% vs. 12.5%). Private insurance conferred survival benefits only for US-born; equalizing such protective benefits would reduce non-citizens’ mortality by 0.50 deaths per 1,000 PYs, all else equal.

**Conclusions:** Age at diagnosis and insurance together explained only a modest share of immigrants’ cancer mortality advantage, with underlying health selection potentially continuing as the dominant driver. Our analysis nonetheless suggests a likely sizable role for protective insurance coverage, the lack of which may threaten immigrants’ access to cancer care and survival prospects.

## INTRODUCTION

Differences in cancer outcomes by immigration status are well-documented across high-income countries—foreign-born individuals often exhibit *lower* overall cancer incidence and mortality than native-born populations, a phenomenon often attributed to the “healthy immigrant effect,” which is likely driven by the self-selection of healthier migrants and the preservation of protective pre-migration health capital and behaviors.^1–7^ Yet this “advantage” coexists with structural socioeconomic disadvantage: non-citizen immigrants in the United States (US) are nearly three times as likely to be uninsured, less likely to participate in cancer screening, and more likely to be diagnosed at later stages and younger ages than their US-born counterparts, particularly for breast and prostate cancers.^8–14^ While immigrants’ propensity of diagnosis at younger ages might reflect their overall younger age distributions,^14^ it remains unclear how immigrants’ relative survival is uniquely shaped by health insurance coverage and age at diagnosis, especially insofar as it reflects access to care and early detection.

Immigrants also experience possible erosion of their health advantage over time. The “unhealthy assimilation” hypothesis provides a well-known partial explanation: immigrants gradually adopt host-country lifestyles with longer residence and their health may therefore decline.^15^ In a Swedish cohort spanning 45 years, foreign-born patients were diagnosed with cancer roughly four years earlier than natives and their initial survival advantage diminished over time.^16^ Other studies corroborate this pattern and demonstrate convergence of cancer outcomes between foreign-born and native-born adults with longer residence.^4,5^ Further, while US-born non-Hispanic Black adults had substantially higher cancer mortality than their foreign-born counterparts, this gap was no longer statistically significant for foreign-born adults living longer in the US.^3^ In contrast, one study found that while foreign-born citizens had meaningfully lower all-cause mortality than US-born, no such advantage was observed for cancer-specific mortality, and non-citizen immigrants with lung cancer faced more than twice the mortality risk of their US-born counterparts, only partly attributable to differences in insurance coverage.^8^ Nonetheless, broader evidence across chronic conditions, including cancer, demonstrates diminishing immigrant advantage in morbidity and disability with age, reflecting potential assimilation effects and delayed disease onset among immigrants, while still showing a robust mortality advantage into older age.^7,17^

While a large and growing literature has documented immigrant-US-born differences in cancer outcomes and survival, few studies have formally quantified the role of specific pathways in explaining immigrants’ survival or its erosion over time. Formal analysis of modifiable mechanisms and risk factors can help identify intervention targets beyond usual culprits to improve cancer equity. In this study, using an econometric decomposition framework^18,19^ in population-based data, we empirically distinguish the contributions due to immigrant-US-born differences in the propensities of coverage and diagnosis at a given age from the contributions of differences in the mortality benefits/penalties associated with coverage status and age at diagnosis. In quantifying these pathways, our analysis directly models policy-relevant counterfactual scenarios that equalize insurance coverage and diagnostic timing across groups and how much that equality may change immigrants’ cancer mortality rates relative to the US-born. Our analysis would further uncover more ambiguous yet likely consequential differential risks, where having insurance and getting diagnosed at a given age may be more (or less) protective against cancer mortality for one group relative to the other. Besides its policy relevance, such evidence might also shed etiologic light on the endurance or erosion of immigrants’ lower cancer mortality beyond familiar compositional explanations.

## METHODS

### Data

We analyzed the 2000-2018 National Health Interview Survey (NHIS) prospectively linked to the 2000-2019 National Death Index (NDI), obtained via IPUMS.^20^ As an annual household survey, NHIS provides demographic, socioeconomic, and health characteristics of the US civilian, non-institutionalized population. Linkage to death certificate records from the NDI was performed by the National Center for Health Statistics. For this study, we used the latest available 2000-2019 public-use linked mortality file containing 19 years of mortality follow-up data from the date of survey participation through December 31, 2019.^20^

### Study Sample

We included adults (≥18 years) eligible for mortality follow-up, with known cancer diagnosis status and immigration status (whether US-born and citizen) at baseline. Individuals with childhood cancer diagnoses were excluded since these cancers are etiologically distinct from adult-onset cancers,^21^ which we focus on here. Our eligible sample further excludes respondents aged 85 or older (top-coded at 85) to avoid well-known artificial mortality deceleration at top-coded older age.^22^ Of the 534,359 eligible individuals, our final analytic sample included 525,056 individuals with complete covariate data; those with missing data represented only 1.74% of the eligible sample. Our analyses compare mortality profiles among naturalized citizens (n = 41,491) and non-citizens (n = 46,927), relative to their US-born counterparts (n = 436,638).

### Measures

#### Outcome

Cancer-specific mortality was the primary outcome. For each individual, cause and date of death were ascertained in NDI records, and we constructed their person-time from NHIS interview quarter until their quarter of death or end of follow up on (last quarter of 2019). We categorized cause-specific mortality status into: death from neoplasms (coded = 1), death from other causes (2), and alive or censored (0) at the end of follow-up. Detailed cancer type-specific mortality data is not publicly available.

#### Exposure

Immigration status was measured by combining birthplace and citizenship variables into three categories: US-born (citizens), naturalized (foreign-born) citizens, and non-citizens. This captures legal status differences that may especially affect access to healthcare (e.g., eligibility for Medicaid) and would be obscured by a simple US-born versus foreign-born classification.^23–25^ However, we could not distinguish further heterogeneity since the NHIS does not collect detailed immigration status data. We also considered duration of US residence since arrival. However, limited cell sizes precluded comparisons of mortality across such finer levels. Nonetheless, our immigration status measure inherently incorporates duration of residence as naturalized citizens have on average lived much longer in the US than their non-citizen counterparts (e.g., 85% vs. 37% lived 15+ years, respectively; **Table 1**).

**Table 1.**
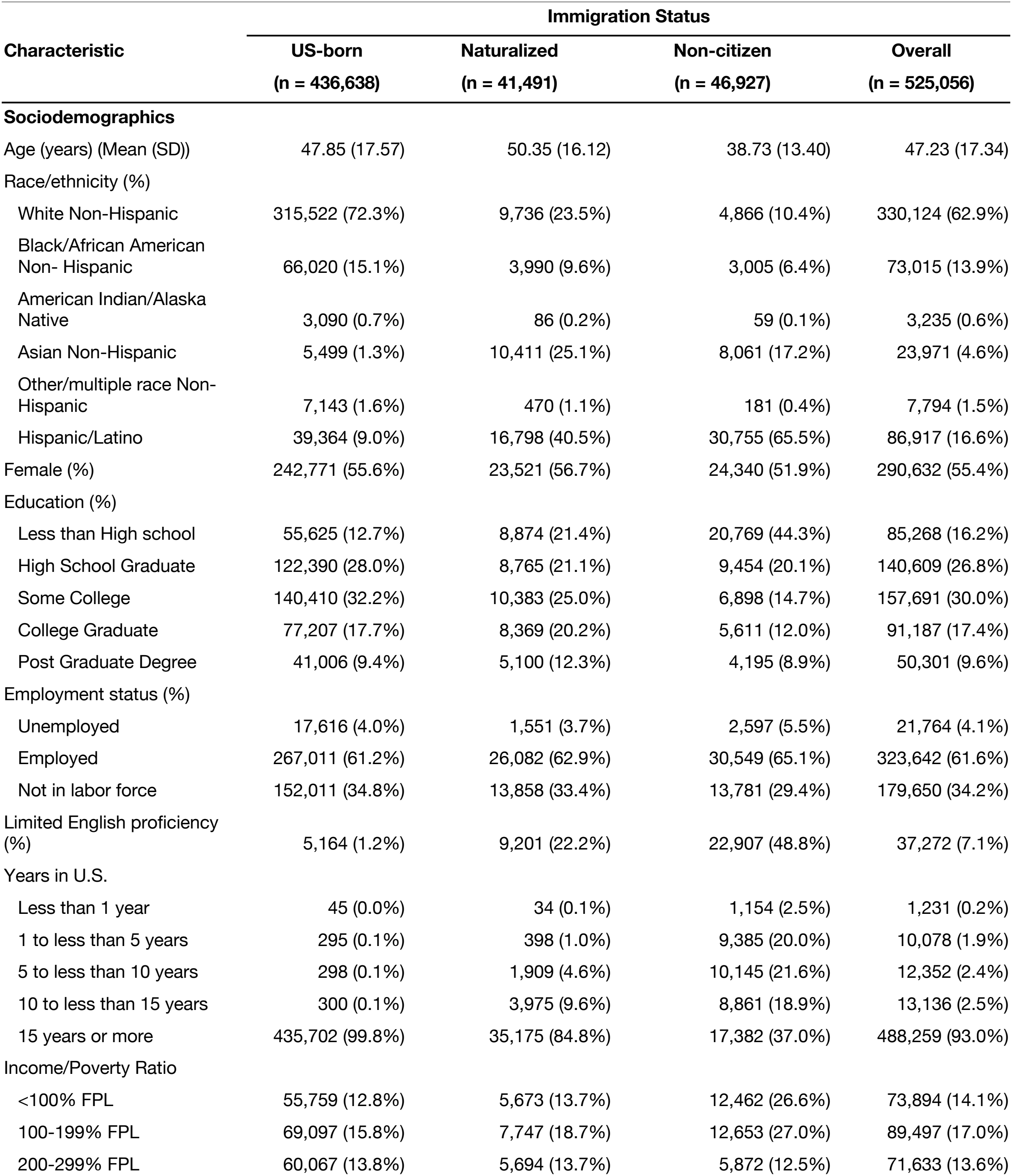
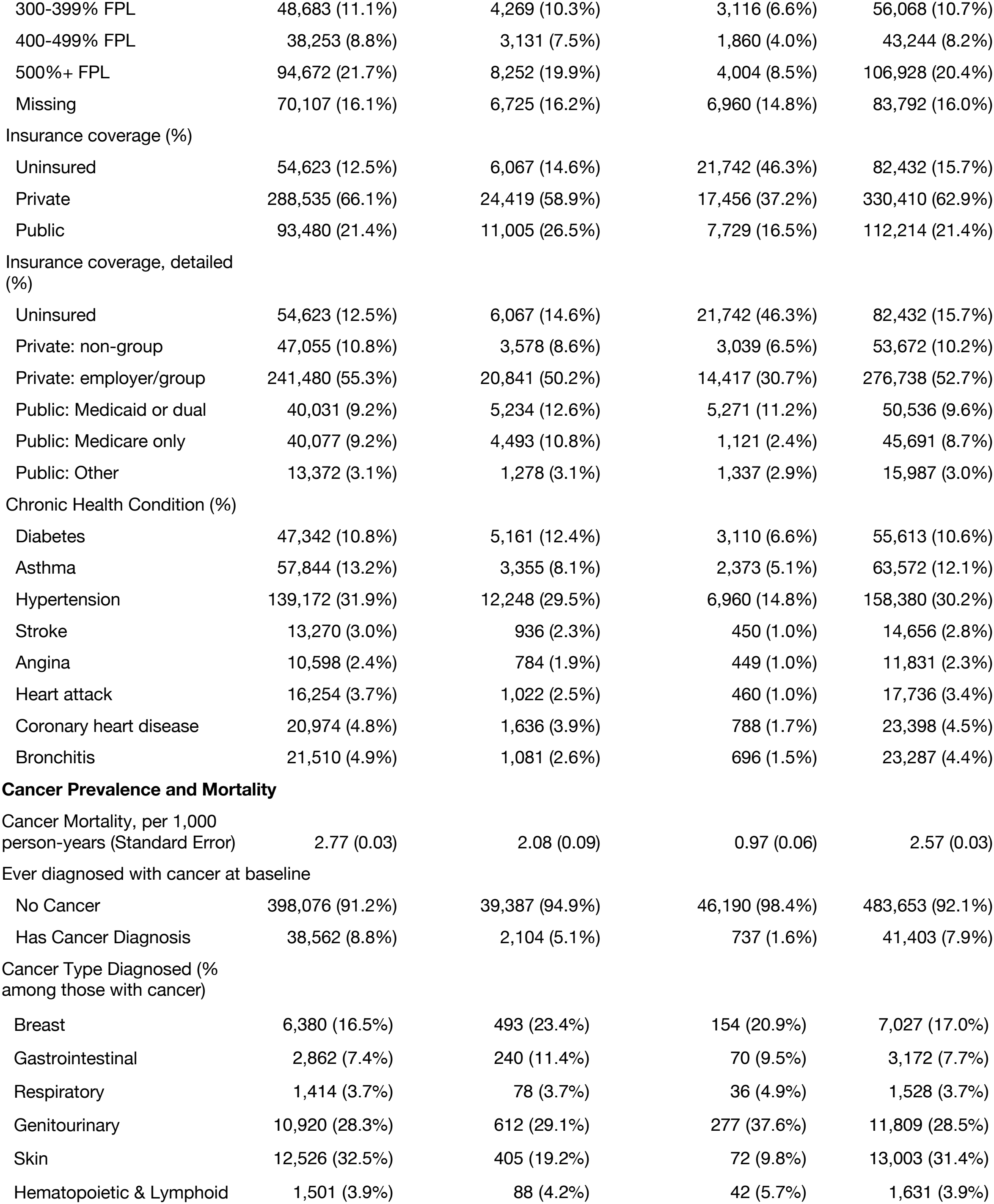
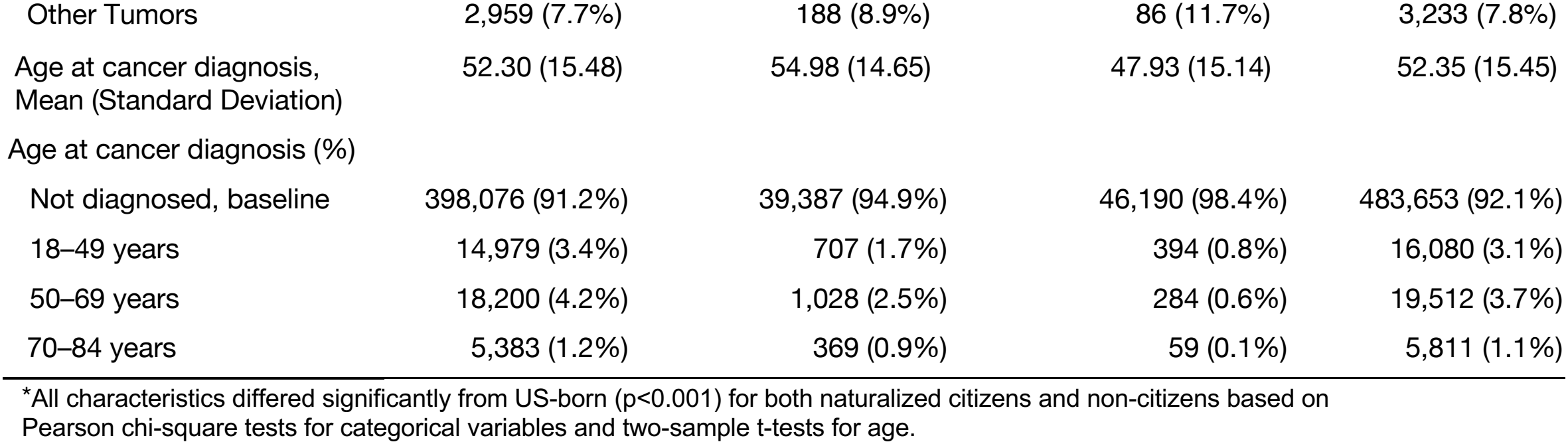
Observed Baseline Characteristics of Sample Participants by Immigration Status, National Health Interview Survey, 2000-2018.

#### Mediators

Health insurance coverage (past year) was coded hierarchically to classify individuals as privately insured, publicly insured, or uninsured. Private insurance included employer-sponsored and directly purchased plans, while public insurance included Medicaid, Medicare, and other government or military coverage. Individuals reporting no coverage were classified as uninsured. While we observe detailed insurance types, our analytical exercises focus on broad private, public, and uninsured categories given sparse mortality counts at finer classifications.

Self-reported age at cancer diagnosis was categorized into four analytic groups: no cancer at baseline; diagnosed at 18–49, 50–69, or 70–84, consistently with age-specific incidence patterns reported in epidemiologic and surveillance sources.^26–28^ Age at diagnosis thus distinguishes early-onset cancers from those that predominantly arise in middle and older adulthood and partially captures access-related variation in early vs. late diagnosis.

#### Covariates

Demographic, clinical, and behavioral covariates were included as predictors of cancer mortality and confounders of the immigrant-US-born mortality gap, following prior work.^8,29–34^ Demographic variables included age (10-year groups), sex (male or female), and self-reported race and Hispanic ethnicity. Socioeconomic variables included highest educational degree completed, employment status, and income/poverty ratio. Respondents were further classified as having limited English proficiency if the NHIS interview was completed in Spanish, both English and Spanish, or another non-English language.

Clinical conditions and comorbidities at baseline were captured using binary indicators for major illnesses, such as diabetes, asthma, and heart diseases, based on participants’ self-report of having been ever diagnosed by a physician. For cancer, we classified self-reported cancer sites into: Breast, Digestive/Gastrointestinal, Respiratory/Thoracic, Genitourinary/Reproductive, Skin, Hematopoietic & Lymphoid, and Other Tumors, based on the earliest diagnosed cancer site, following SEER and American Cancer Society classifications frameworks.^35,36^

### Statistical Analysis

We first estimated descriptive statistics of sample characteristics by immigration status, including differences in cancer diagnosis and mortality rates and insurance coverage across US-born, naturalized citizens, and non-citizen groups. To characterize how our primary mechanistic variables (age at cancer diagnosis and insurance coverage) may drive cancer survival differently across immigration groups, we plotted group-specific, sex-stratified survival curves, adjusted for sociodemographic and health confounders using Cox proportional-hazards models. To model cancer-specific mortality rates directly and set the stage for subsequent decompositions, we fitted a set of Poisson incidence models with person-year offsets separately for each immigration group in addition to a set of pooled models for the full sample. Poisson regression with a person-time offset is a standard approach for analyzing cause-specific mortality, as it directly models the log-mortality rate as a linear function of covariates and uses the offset to account for differential follow-up time.^37^ Under piecewise constant hazards, Poisson with offset is equivalent to Cox yet is computationally faster, more readily accommodates non-proportional hazards, and offers greater versatility for mediation and decomposition.^38,39^ Each set of Poisson models was sequentially adjusted for baseline sociodemographic and health confounders (Specification 1), age at cancer diagnosis (Specification 2), and health insurance coverage (Specification 3). Sequential adjustment of the pooled model allows us to observe potential attenuation (evidence of mediation) in the immigrant-US-born mortality gap upon adjustment of our mediators. On the other hand, sequential adjustment of the immigration group-specific models allows us to observe how associations of the mediators with mortality differ across immigration groups (evidence of interaction).

### Decomposition

To quantify the contributions of age at diagnosis and insurance to observed immigration-based gaps in cancer mortality, we employed econometric decomposition.^40,41^ While widely used in the social sciences to dissect group differences, these methods have growing epidemiologic applications for interrogating mechanisms of health inequality.^18,42^ In our context, the overall gap in mortality rates between immigration groups (e.g., US-born vs. non-citizens) can be statistically decomposed twofold into: 1) a component attributable to group differences in the distribution of observed factors, interpretable as differential exposure (ΔE); and 2) a component attributable to group differences in the associations between those factors and the outcome, interpretable as differential susceptibility or risk (ΔR).^18,19^ ΔE and ΔR capture the total change in the mortality gap that would be expected if, respectively, exposure to and mortality risk associated with the considered factors (i.e., mediators in question) in the socially disadvantaged group were set, by means of some intervention(s), to the levels among their socially advantaged counterparts. Such hypothetical “interventions” are *ceteris paribus* with regards to adjusted confounders of the associations among immigration status, the mediators in question, and mortality.^43,44^

### Modelling Strategy

We implemented this decomposition using Stata’s -mvdcmp- package, which extends the Oaxaca-Blinder decomposition to Poisson nonlinear models and provides detailed contributions of covariates.^45^ Our approach builds on earlier work matching decomposition contributions to the theoretical pathways of differential exposure and differential risk/susceptibility underlying health disparities and causal strategy for their decomposition.^18,19,41^ We performed decompositions for our two mediators (age at diagnosis and insurance) using the same sequential specifications above, adjusting for demographic and pre-existing health confounders and then each mediator in group-specific Poisson models of cancer mortality. We conducted two sets of such sequential decompositions of cancer mortality rates, among (1) naturalized citizens versus US-born and (2) non-citizens versus US-born. Each decomposition was ‘detailed’,^40,45^ estimating the portions of each pairwise group mortality gap attributable to pairwise differences in (grouped) age at diagnosis and insurance type as well as those attributable to pairwise differences in the mortality risks associated with these mediators, holding constant adjusted confounders.

Our main decompositions include the full sample, most of which were not diagnosed at baseline although many may have been later diagnosed during follow up (median 9.25 years, IQR: 5–14). Accordingly, our main results address population-wide cancer mortality patterns beyond just cancer survivors. Turning to cancer survivors, we conducted an additional set of decompositions restricted to individuals with self-reported cancer diagnosis(es) at baseline. We also performed sex-stratified decompositions following the same scheme as the main analysis to assess sex differences in contributions. Due to limited cell sizes, these subgroup analyses are underpowered and only exploratory. All analyses were performed in Stata/SE 18.0 (StataCorp LP, College Station, Texas) and accounted for the NHIS complex survey design.

## RESULTS

**Table 1** lists baseline characteristics of the study sample. US-born respondents were on average 47 years old and predominantly White non-Hispanic (62.9%), while non-citizens were younger (38.73) and naturalized citizens were older (50.35). Women made up over half of the sample (55.4%). With 64.4% having a high school degree or less and 26.6% poor, non-citizens had the lowest educational attainment and highest poverty level of all groups. Nearly half (48.8%) of non-citizens also completed the NHIS interview in a language other than English. Relative to the US-born, non-citizens were also far more likely to be uninsured (12.5% vs. 46.3%) and less likely to have private employer-sponsored coverage (55.3% vs. 30.72%) or public coverage, especially Medicare. However, non-citizens had consistently much lower prevalence of chronic conditions than the US-born (e.g., 6.6% vs. 10.8% for diabetes and 14.8% vs. 31.9% for hypertension, respectively).

We observe 14,619 cancer deaths in the study period, representing 2.78% of the sample. Cancer mortality per 1000 person-years (PY) was highest for US-born adults (2.77), followed by naturalized and non-citizens at rates of 2.08 and 0.97, respectively (**Table 1**). About 8.8% of US-born participants were diagnosed with cancer at baseline, relative to only 5.1% and 1.6% among naturalized and non-citizens, respectively. Non-citizens were also diagnosed at a relatively younger age (47.9).

Adjusting for baseline sociodemographic and health confounders, we find that naturalized and non-citizens had lower cancer mortality relative to US-born counterparts: mortality rate ratios (MRRs) were 0.77 (95% Confidence Intervals [CI]: 0.70, 0.85) and 0.75 (95% CI: 0.66, 0.85), respectively (**Table 2**, Specification 1). Further adjustment for age at cancer diagnosis did not affect these estimates (Specification 2). However, in immigration group-specific models we find differential associations between age at diagnosis and mortality: among the US-born, MRRs rise with age, from 2.99 (95% CI: 2.62, 3.41) for those diagnosed at 18-49 to 3.53 (95% CI: 3.12, 4.00) for those diagnosed at 70-84, relative to those not diagnosed at baseline. Among naturalized and non-citizens, the reverse was generally true where the oldest age group (70-84) had the lowest mortality, 3.36 (95% CI: 2.14, 5.28) and 2.97 (95% CI: 0.87, 10.15) respectively (**Table 2**, Specification 2). Sex-stratified adjusted survival curves confirm this overall pattern among *women*; however, male immigrants showed similar survival patterns as their US-born counterparts (**Supp Figure 1A**).

**Figure 1.**
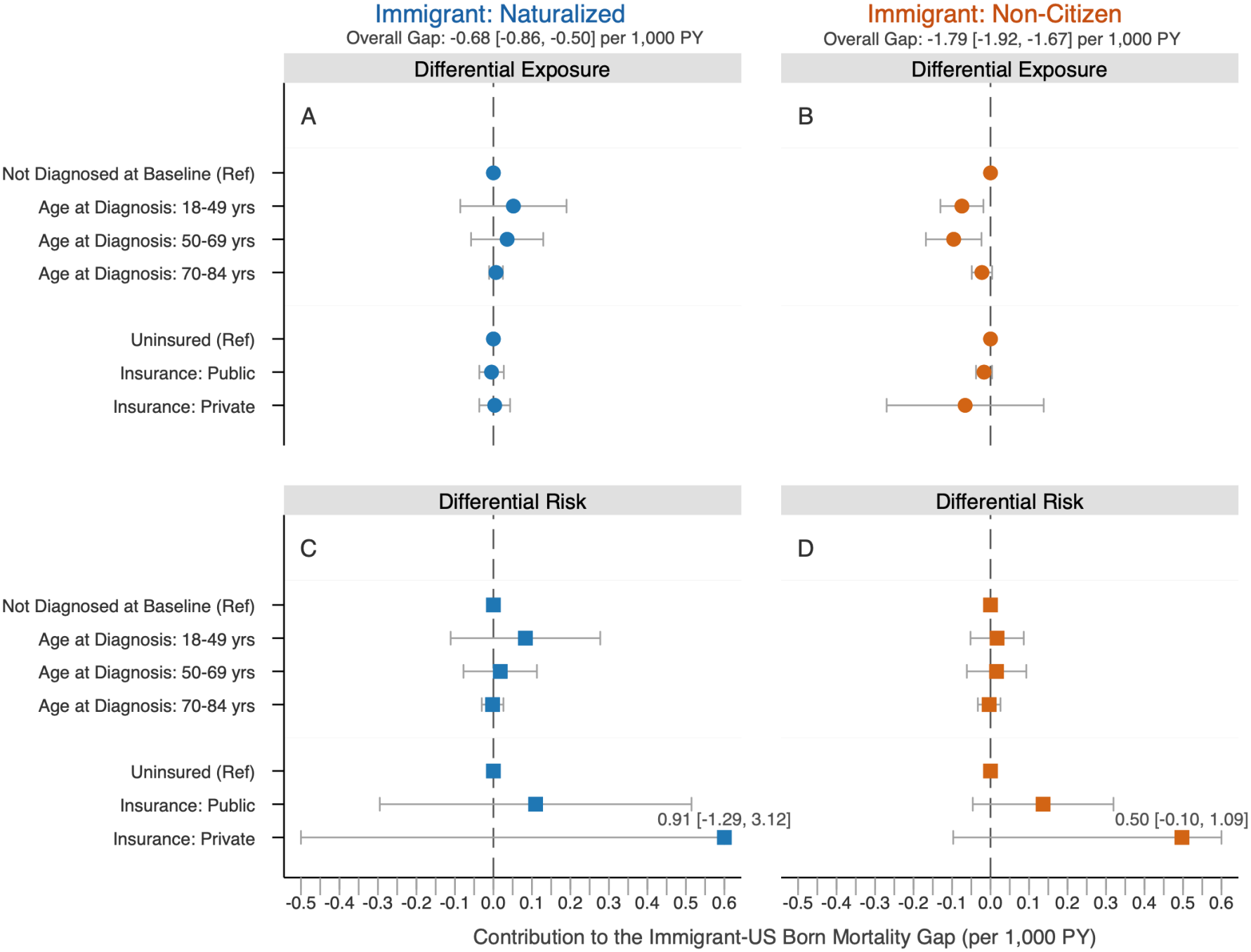
**Decomposition of the Immigrant–U.S.-Born Mortality Gap into Contributions from Differential Exposure and Differential Risk, National Health Interview Survey, 2000-2018** Notes: Estimates represent absolute contributions to the observed mortality gap (per 1,000 person-years). Contributions are partitioned into components attributable to differential exposure (group differences in covariate distributions) and differential risk (group differences in covariate coefficients). All models adjust for baseline demographic and clinical characteristics, including age group, sex, race, interview language, cancer type, education level, poverty/income ratio, employment status, and comorbid conditions (diabetes, asthma, hypertension, stroke, angina pectoris, heart attack, coronary heart disease, and bronchitis). Estimates for insurance contributions further adjust for age at diagnosis contributions. U.S.-born vs. non-citizen comparisons included 483,565 participants, whereas U.S.-born vs. naturalized citizen comparisons included 478,129 participants. Positive values indicate contributions that widen the mortality gap, while negative values indicate contributions that reduce/explain the gap.

**Table 2.**
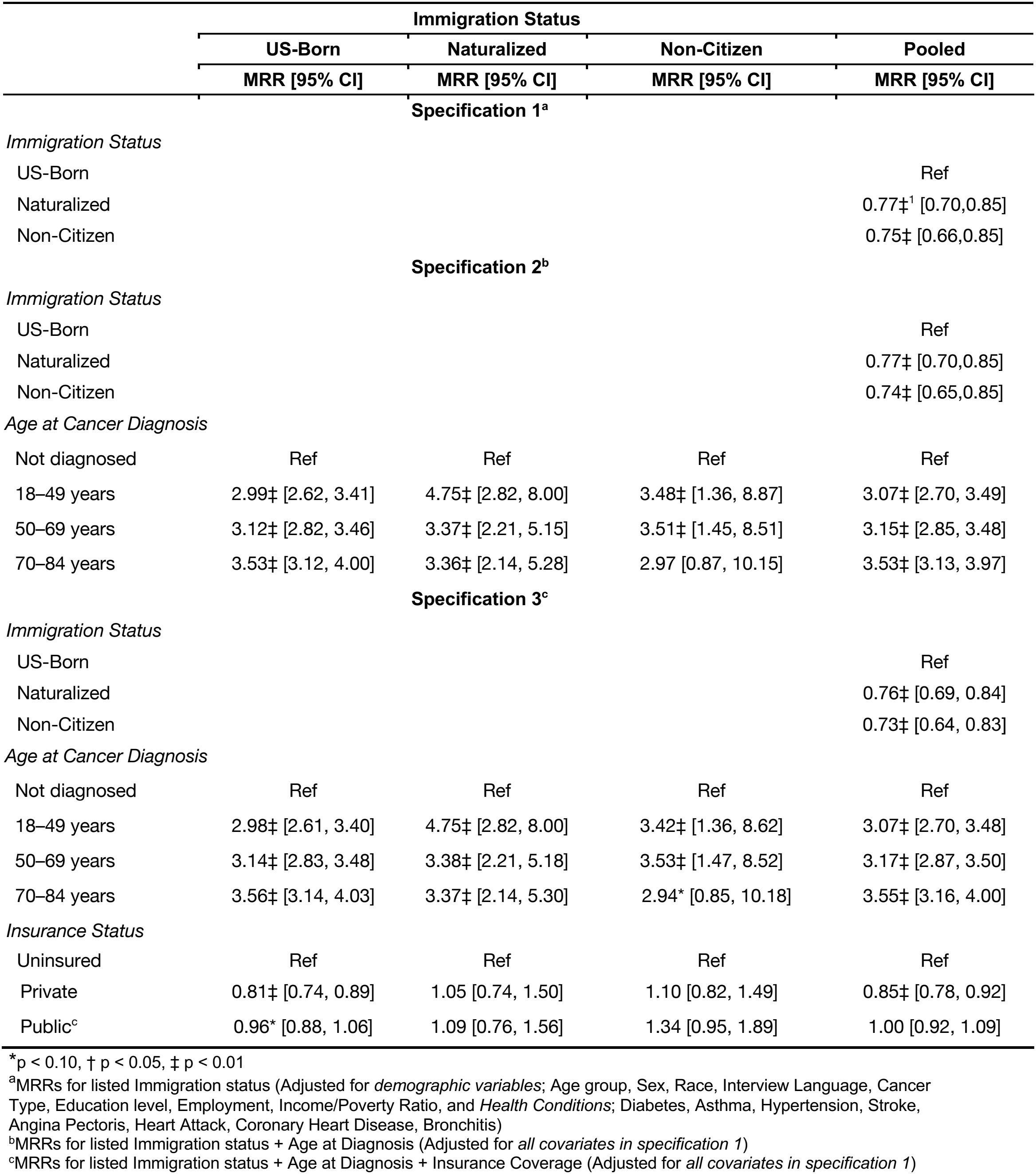
Sequentially Adjusted Mortality Rate Ratios (MRR) of Age at Cancer Diagnosis and Insurance Coverage With Cancer Mortality Stratified by Immigration Status, National Health Interview Survey, 2000-2018.

|  | **Immigration Status** |  |  |  |
|  | **US-Born** | **Naturalized** | **Non-Citizen** | **Pooled** |
|  | **MRR [95% CI]** | **MRR [95% CI]** | **MRR [95% CI]** | **MRR [95% CI]** |
|---|---|---|---|---|
| **Specification 1<sup>a</sup>** |  |  |  |  |
| *Immigration Status* |  |  |  |  |
| US-Born |  |  |  | Ref |
| Naturalized |  |  |  | 0.77‡<sup>1</sup> [0.70,0.85] |
| Non-Citizen |  |  |  | 0.75‡ [0.66,0.85] |
| **Specification 2<sup>b</sup>** |  |  |  |  |
| *Immigration Status* |  |  |  |  |
| US-Born |  |  |  | Ref |
| Naturalized |  |  |  | 0.77‡ [0.70,0.85] |
| Non-Citizen |  |  |  | 0.74‡ [0.65,0.85] |
| *Age at Cancer Diagnosis* |  |  |  |  |
| Not diagnosed | Ref | Ref | Ref | Ref |
| 18–49 years | 2.99‡ [2.62, 3.41] | 4.75‡ [2.82, 8.00] | 3.48‡ [1.36, 8.87] | 3.07‡ [2.70, 3.49] |
| 50–69 years | 3.12‡ [2.82, 3.46] | 3.37‡ [2.21, 5.15] | 3.51‡ [1.45, 8.51] | 3.15‡ [2.85, 3.48] |
| 70–84 years | 3.53‡ [3.12, 4.00] | 3.36‡ [2.14, 5.28] | 2.97 [0.87, 10.15] | 3.53‡ [3.13, 3.97] |
| **Specification 3<sup>c</sup>** |  |  |  |  |
| *Immigration Status* |  |  |  |  |
| US-Born |  |  |  | Ref |
| Naturalized |  |  |  | 0.76‡ [0.69, 0.84] |
| Non-Citizen |  |  |  | 0.73‡ [0.64, 0.83] |
| *Age at Cancer Diagnosis* |  |  |  |  |
| Not diagnosed | Ref | Ref | Ref | Ref |
| 18–49 years | 2.98‡ [2.61, 3.40] | 4.75‡ [2.82, 8.00] | 3.42‡ [1.36, 8.62] | 3.07‡ [2.70, 3.48] |
| 50–69 years | 3.14‡ [2.83, 3.48] | 3.38‡ [2.21, 5.18] | 3.53‡ [1.47, 8.52] | 3.17‡ [2.87, 3.50] |
| 70–84 years | 3.56‡ [3.14, 4.03] | 3.37‡ [2.14, 5.30] | 2.94* [0.85, 10.18] | 3.55‡ [3.16, 4.00] |
| *Insurance Status* |  |  |  |  |
| Uninsured | Ref | Ref | Ref | Ref |
| Private | 0.81‡ [0.74, 0.89] | 1.05 [0.74, 1.50] | 1.10 [0.82, 1.49] | 0.85‡ [0.78, 0.92] |
| Public<sup>c</sup> | 0.96* [0.88, 1.06] | 1.09 [0.76, 1.56] | 1.34 [0.95, 1.89] | 1.00 [0.92, 1.09] |

\*p < 0.10, † p < 0.05, ‡ p < 0.01
<sup>a</sup>MRRs for listed Immigration status (Adjusted for *demographic variables*; Age group, Sex, Race, Interview Language, Cancer Type, Education level, Employment, Income/Poverty Ratio, and *Health Conditions*; Diabetes, Asthma, Hypertension, Stroke, Angina Pectoris, Heart Attack, Coronary Heart Disease, Bronchitis)
<sup>b</sup>MRRs for listed Immigration status + Age at Diagnosis (Adjusted for *all covariates in specification 1*)
<sup>c</sup>MRRs for listed Immigration status + Age at Diagnosis + Insurance Coverage (Adjusted for *all covariates in specification 1*)

Further adjusting for insurance coverage, there was minimal attenuation in the immigrant-US-born mortality gap. Relative to being uninsured, having public or especially private insurance was protective *only* among the US-born (MRR: 0.96 [0.88, 1.06] and 0.81 [95% CI: 0.74, 0.89], respectively) but not among immigrant groups (**Table 2**, Specification 3). Sex-stratified adjusted survival curves also confirm the lack of mortality benefit from insurance among immigrants (**Supp Figure 1B**).

The absolute mortality gap between non-citizens and US-born was large (−1.79 deaths/1,000 PY; 95% CI: −1.92, −1.67). Lower propensity of cancer diagnosis at all ages among non-citizens appears to explain 11.46% of non-citizens’ mortality advantage relative to their US-born counterparts, and this contribution remained stable after adjusting for insurance (**Table 3**, Specifications 2 and 3; **Figure 1B**). While differential exposure to insurance coverage (i.e., lower coverage rates among immigrants) was substantial (**Table 1**), its contribution to the mortality gap was minimal. Nonetheless, the differential lack of mortality protection from private insurance among non-citizens appears associated with *higher* mortality by ∼27.7% or 0.50 deaths/1,000 PY (95% CI: −0.10, 1.10), operating in the opposite direction of the overall gap, thereby suppressing non-citizens’ mortality advantage (**Table 3**, Specification 3; **Figure 1D**). In other words, had private insurance been as protective as among the US-born, non-citizens would have experienced ∼27.7% lower mortality. We observe similar but weaker patterns with public insurance. The naturalized-US-born mortality gap was considerably smaller (−0.68 cases/1,000 PY; 95% CI: −0.86, −0.50), and contributions from differential exposure and risk pathways were statistically unstable (**Table 3**, **Figure 2**).

**Table 3.** Adjusted Contributions of Age at Diagnosis and Insurance Coverage to the Observed Immigration Status Inequality in Cancer Mortality, National Health Interview Survey, 2000-2018.

|  | **Differential Exposure (ΔE)** |  | **Differential Risk (ΔR)** |  |
|  | **Absolute<sup>s</sup>,<br>Cases/1,000 PYs [95% CI]** | **Relative %** | **Absolute,<br>Cases/1,000 PYs [95% CI]** | **Relative %** |
|---|---|---|---|---|
|  |  | **U.S. Born - Non-Citizen** (N = 483,565) |  |  |
| **Specification 2<sup>a</sup>** |  | *Overall: -1.79 [-1.92, -1.67] deaths/1,000 PYs* |  |  |
| *Age at Cancer Diagnosis* |  |  |  |  |
| 18-49 years | -0.08‡<sup>1</sup> [-0.14, -0.02] | 4.46 | 0.02 [-0.05, 0.08] | -0.90 |
| 50-69 years | -0.10† [-0.18, -0.02] | 5.66 | 0.01 [-0.06, 0.08] | -0.78 |
| 69-84 years | -0.02* [-0.05, 0.00] | 1.34 | 0.00 [-0.03, 0.02] | 0.17 |
| Total |  | 11.46 |  | -1.51 |
| **Specification 3<sup>b</sup>** |  |  |  |  |
| *Age at Cancer Diagnosis* |  |  |  |  |
| 18–49 years | -0.07‡ [-0.13,-0.02] | 4.15 | 0.02 [-0.05, 0.09] | -0.96 |
| 50–69 years | -0.09† [-0.17, -0.02] | 5.34 | 0.02 [-0.06, 0.09] | -0.88 |
| 70–84 years | -0.02* [-0.05, 0.00] | 1.24 | -0.00 [-0.03, 0.03] | 0.20 |
| Total |  | 10.73 |  | -1.64 |
| *Insurance Status* |  |  |  |  |
| Private | -0.07 [-0.27, 0.14] | 3.67 | 0.50 [-0.10, 1.10] | -27.73 |
| Public | -0.02 [-0.04, 0.00] | 0.94 | 0.16 [-0.05, 0.32] | -7.62 |
| Total |  | 4.61 |  | -35.35 |
|  |  | **U.S. Born – Naturalized** (N = 478,129) |  |  |
| **Specification 2<sup>a</sup>** |  | *Overall: -0.68 [-0.86, -0.50] deaths/1,000 PYs* |  |  |
| *Age at Cancer Diagnosis* |  |  |  |  |
| 18-49 years | 0.05 [-0.08, 0.19] | -7.75 | 0.08 [-0.09, 0.24] | -11.06 |
| 50-69 years | 0.04 [-0.06, 0.13] | -5.31 | 0.02 [-0.07, 0.10] | -2.43 |
| 69-84 years | 0.01 [-0.01, 0.02] | -1.01 | -0.00 [-0.03, 0.02] | 0.26 |
| Total |  | -14.07 |  | -13.23 |
| **Specification 3<sup>b</sup>** |  |  |  |  |
| *Age at Cancer Diagnosis* |  |  |  |  |
| 18–49 years | 0.05 [-0.08,0.19] | -7.62 | 0.09 [-0.12, 0.29] | -12.22 |
| 50–69 years | 0.04 [-0.06, 0.13] | -5.24 | 0.02 [-0.08, 0.12] | -2.59 |
| 70–84 years | 0.01 [-0.01,0.02] | -0.99 | -0.00 [-0.03, 0.03] | 0.31 |
| Total |  | -13.85 |  | -14.50 |
| *Insurance Status* |  |  |  |  |
| Private | 0.00 [-0.04,0.05] | -0.49 | 0.91 [-1.29, 3.11] | -134.03 |
| Public | -0.00 [-0.04,0.03] | 0.71 | 0.11 [-0.30, 0.51] | -16.11 |
| Total |  | 0.22 |  | -150.14 |

<sup>1</sup>\*p < 0.10, † p < 0.05, ‡ p < 0.01
<sup>s</sup> “Absolute” columns list absolute contributions (number of cases per 1,000 person-years) to inequality by each factor through differential exposure and differential risk. “Relative” columns list those contributions as a percentage of the inequality.
<sup>a</sup>Adjusted for demographic variables; Age group, Sex, Race, Interview Language, Cancer Type, Education level, Employment, Income/Poverty ratio, and health conditions; Diabetes, Asthma, Hypertension, Stroke, Angina Pectoris, Heart Attack, Coronary Heart Disease, Bronchitis) + Age at Diagnosis
<sup>b</sup>Adjusted for all covariates in specification 2a + Insurance Coverage.

Supplemental sex-stratified analyses showed broadly consistent patterns with the primary analysis. The mortality advantage was slightly larger among males than females respectively for both comparisons (non-citizen: −1.92 vs. −1.71; naturalized: −0.82 vs. −0.56 deaths/1,000 PY). Differential-exposure contributions from age at diagnosis explained more of the female than male non-citizen-US-born mortality gaps (∼19.5% vs. ∼14.5% total). On the other hand, the differential-risk contribution from private insurance appeared larger, though imprecise, among males than females suggesting that the lack of protection from private insurance may be more consequential among male non-citizens **(Supp. Table 1)**.

In the cancer survivors subsample, the non-citizen-US-born mortality gap was considerably larger (−3.06 cases/1,000 PY; 95% CI: −5.60, −0.56) than in the overall sample (**Table 4**). Unlike primary findings, variations related to neither age at diagnosis nor insurance coverage accounted for much of this gap. However, among naturalized/US-born cancer survivors, lower propensity of diagnosis at oldest and youngest ages explained ∼50% of the naturalized mortality advantage whereas lower protection from insurance still appeared to erode that advantage (**Table 4**).

**Table 4.**
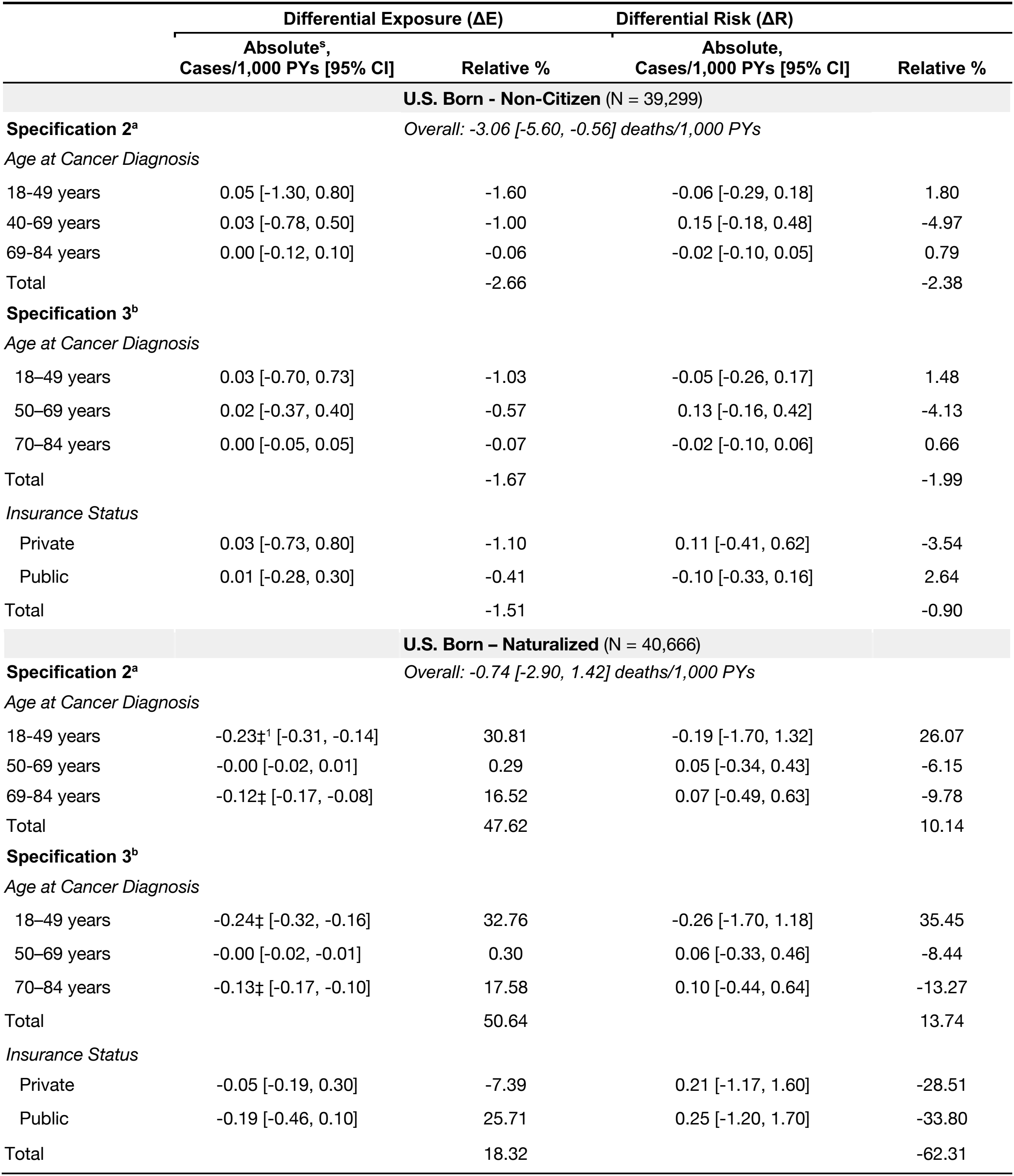
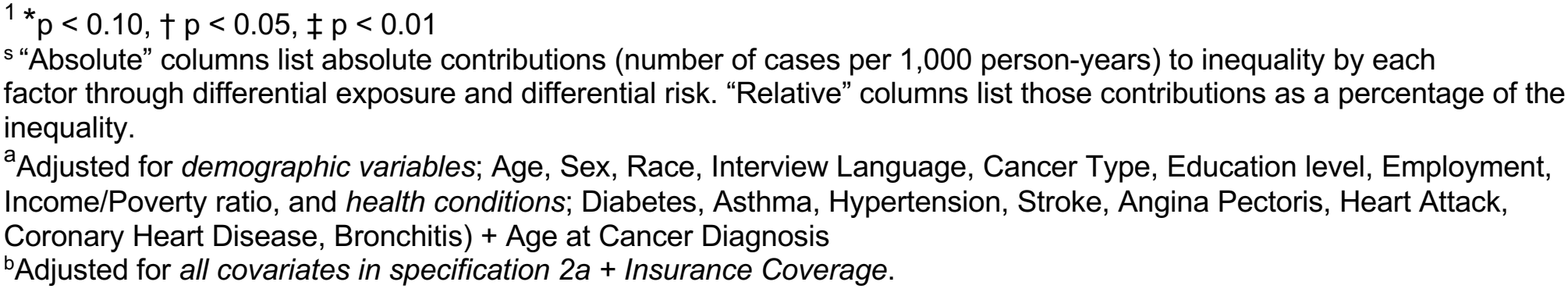
Adjusted Contributions of Age at Diagnosis and Insurance Coverage to the Observed Immigration Status Inequality in Cancer Mortality, National Health Interview Survey, 2000-2018, *Cancer Survivors Only*.

|  | **Differential Exposure (ΔE)** |  | **Differential Risk (ΔR)** |  |
|  | **Absolute<sup>s</sup>,<br>Cases/1,000 PYs [95% CI]** | **Relative %** | **Absolute,<br>Cases/1,000 PYs [95% CI]** | **Relative %** |
|---|---|---|---|---|
|  |  | **U.S. Born - Non-Citizen** (N = 39,299) |  |  |
| **Specification 2<sup>a</sup>** |  | *Overall: -3.06 [-5.60, -0.56] deaths/1,000 PYs* |  |  |
| *Age at Cancer Diagnosis* |  |  |  |  |
| 18-49 years | 0.05 [-1.30, 0.80] | -1.60 | -0.06 [-0.29, 0.18] | 1.80 |
| 40-69 years | 0.03 [-0.78, 0.50] | -1.00 | 0.15 [-0.18, 0.48] | -4.97 |
| 69-84 years | 0.00 [-0.12, 0.10] | -0.06 | -0.02 [-0.10, 0.05] | 0.79 |
| Total |  | -2.66 |  | -2.38 |
| **Specification 3<sup>b</sup>** |  |  |  |  |
| *Age at Cancer Diagnosis* |  |  |  |  |
| 18–49 years | 0.03 [-0.70, 0.73] | -1.03 | -0.05 [-0.26, 0.17] | 1.48 |
| 50–69 years | 0.02 [-0.37, 0.40] | -0.57 | 0.13 [-0.16, 0.42] | -4.13 |
| 70–84 years | 0.00 [-0.05, 0.05] | -0.07 | -0.02 [-0.10, 0.06] | 0.66 |
| Total |  | -1.67 |  | -1.99 |
| *Insurance Status* |  |  |  |  |
| Private | 0.03 [-0.73, 0.80] | -1.10 | 0.11 [-0.41, 0.62] | -3.54 |
| Public | 0.01 [-0.28, 0.30] | -0.41 | -0.10 [-0.33, 0.16] | 2.64 |
| Total |  | -1.51 |  | -0.90 |
|  |  | **U.S. Born – Naturalized** (N = 40,666) |  |  |
| **Specification 2<sup>a</sup>** |  | *Overall: -0.74 [-2.90, 1.42] deaths/1,000 PYs* |  |  |
| *Age at Cancer Diagnosis* |  |  |  |  |
| 18-49 years | -0.23‡<sup>1</sup> [-0.31, -0.14] | 30.81 | -0.19 [-1.70, 1.32] | 26.07 |
| 50-69 years | -0.00 [-0.02, 0.01] | 0.29 | 0.05 [-0.34, 0.43] | -6.15 |
| 69-84 years | -0.12‡ [-0.17, -0.08] | 16.52 | 0.07 [-0.49, 0.63] | -9.78 |
| Total |  | 47.62 |  | 10.14 |
| **Specification 3<sup>b</sup>** |  |  |  |  |
| *Age at Cancer Diagnosis* |  |  |  |  |
| 18–49 years | -0.24‡ [-0.32, -0.16] | 32.76 | -0.26 [-1.70, 1.18] | 35.45 |
| 50–69 years | -0.00 [-0.02, -0.01] | 0.30 | 0.06 [-0.33, 0.46] | -8.44 |
| 70–84 years | -0.13‡ [-0.17, -0.10] | 17.58 | 0.10 [-0.44, 0.64] | -13.27 |
| Total |  | 50.64 |  | 13.74 |
| *Insurance Status* |  |  |  |  |
| Private | -0.05 [-0.19, 0.30] | -7.39 | 0.21 [-1.17, 1.60] | -28.51 |
| Public | -0.19 [-0.46, 0.10] | 25.71 | 0.25 [-1.20, 1.70] | -33.80 |
| Total |  | 18.32 |  | -62.31 |

<sup>1</sup> \*p < 0.10, † p < 0.05, ‡ p < 0.01
<sup>s</sup> “Absolute” columns list absolute contributions (number of cases per 1,000 person-years) to inequality by each factor through differential exposure and differential risk. “Relative” columns list those contributions as a percentage of the inequality.
<sup>a</sup>Adjusted for *demographic variables*; Age, Sex, Race, Interview Language, Cancer Type, Education level, Employment, Income/Poverty ratio, and *health conditions*; Diabetes, Asthma, Hypertension, Stroke, Angina Pectoris, Heart Attack, Coronary Heart Disease, Bronchitis) + Age at Cancer Diagnosis
<sup>b</sup>Adjusted for *all covariates in specification 2a + Insurance Coverage*.

## DISCUSSION

Our study quantified the contributions of immigrant differentials in age at diagnosis and insurance to immigration-related gaps in adult cancer mortality over 2000-2018. Our analysis revealed four key findings. First, we find ∼25% lower cancer mortality among immigrants, more so among non-citizens than the naturalized, compared to the US-born over 9.25 years of follow-up. This is consistent with prior evidence of 20-30% lower overall and cancer mortality among immigrants.^2,3^ While non-citizens have much lower *observed* mortality than naturalized citizens relative to the US-born, adjusted comparisons suggest similar relative mortality gaps between each immigrant group and their US-born counterparts. Since each immigrant group also proxies duration of US residence (naturalized longer than non-citizen), adjusted gaps do not suggest notable erosion of immigrants’ survival advantage with longer residence, consistently with earlier analyses of NHIS mortality data.^3^

Second, immigrants were diagnosed with cancer at younger ages and were overall less likely to be diagnosed than US-born individuals. Nonetheless, while the US-born experience a straightforward gradient of increasing cancer mortality with older age at diagnosis, younger immigrants appear to experience higher mortality than those 70-84 years old. This is also consistent with prior evidence that relative to the US-born, cancer is disproportionately more lethal for immigrants despite their lower cancer prevalence.^17^ The relatively lower mortality with diagnosis at 70-84 likely reflects several factors, including survivor selection among unusually resilient immigrant subgroups and competing causes of death claiming immigrants before cancer becomes the proximate cause.^46^ Further, potential ‘salmon bias,’ where sickest immigrants may return to their origin countries, artificially lowering the mortality of those who remain, may be more consequential in the cancer-specific context where non-citizens facing high uninsurance rates and costly cancer care may be most likely to return.^47,48^

Thirdly, while immigrant groups, particularly non-citizens, were substantially less likely to be insured than the US-born, as in prior work,^8^ such nominal coverage status differentials do not appear to explain differential cancer mortality rates across immigration groups. Nonetheless, insurance coverage, especially private, protected against cancer mortality *only* among the US-born. One possible explanation is that immigration status both reduces the likelihood of receiving employer-sponsored insurance (as we observe) and limits plan generosity when coverage becomes available. For instance, non-citizens are less likely to work for employers that offer generous health insurance, and shorter job tenure, part-time status, and non-union membership, which immigrant workers disproportionately experience, further reduce the likelihood of securing employment-based coverage.^49,50^

Fourth, our decomposition analyses tie these differentials togethers. We find that age at diagnosis and insurance together explain only modest shares of the observed cancer mortality gaps by immigration status. Lower propensity of cancer diagnosis at all ages among non-citizens accounted for a sizable share (over 10%) of the non-citizen mortality advantage relative to their US-born counterparts, especially among females. The modest magnitude, however, suggests that the remaining disparity is driven by differentials in factors other than our measured mediators and control variables. On the other hand, given the differential lack of mortality protection from insurance coverage, particularly private, non-citizens’ mortality appeared over 27% higher than it would have been with equal insurance protection. Estimates of insurance-related differential risk contributions were not statistically significant, however, and were imprecise in the naturalized-US-born comparison.

Sex-stratified analyses were broadly consistent with the primary findings but revealed notable heterogeneity. While female cancer mortality was lower than male across all groups, immigrants’ mortality advantage relative to the US-born was wider in absolute terms among males than females despite adjusting for sex-specific cancer types, with US-born males having the highest mortality risk of all groups. The role of systematic sex-based differentials in staging or severity at presentation across immigration groups cannot be ruled out.^51^ In the cancer survivors subsample, the overall mortality gaps were larger and more difficult to explain. Among non-citizen cancer survivors, our null findings might reflect an especially strong ‘salmon bias’ dynamic if the sickest non-citizen cancer patients (e.g., due to advanced staging or fatal cancers) disproportionately return to their country of origin, leaving behind a severely selected non-citizen subsample that faces fewer structural health and economic barriers relative to the broader non-citizen population.

Besides common selection challenges, we note a few additional limitations. Since we only have baseline measures, mortality effects of later changes in insurance, immigration status, and cancer diagnosis over the follow-up period may partially account for our findings. While we cannot directly isolate these later effects, our models rule out their major confounding via control for several key sociodemographic and health status parent measures at baseline. We also rely on self-reported status and age of cancer diagnosis in the NHIS, which lacks precise data on diagnosis dates, staging, or severity. Without such data, it is difficult to fully capture the consequences of access barriers (e.g., advanced stage at diagnosis) and selection issues. We attempt to adjust for severity-related heterogeneity by controlling cancer site indicators. Further, while our main analysis is prospective and population-based, we observe few cancer cases at baseline (∼8%) and only infer future incidence among those who eventually experience cancer-specific death. While we attempt to harness greater cancer-related variability in our survivors-only secondary analysis, we had insufficient statistical power to reliably estimate contributions in this subsample. Lastly, as NHIS lacks detailed legal status data, observed mortality gaps likely reflect aggregate experiences of distinct immigrant subgroups, including temporary, humanitarian, and undocumented, whose cancer outcomes likely differ from the non-citizen averages we study. Due to limited data, we likewise could not assess important heterogeneity by immigration status and ancestry/ethnicity and focused on citizenship differences as directly relevant for insurance coverage.

## CONCLUSION

Our study highlights a few policy-relevant pathways to improving cancer mortality by immigration status. While immigrants, particularly non-citizens, are disproportionately uninsured and less likely to have cancer, these differentials explain only modest fractions of the immigrant-US-born mortality gaps. The persistence of a large residual advantage suggests immigrants’ enduring health capital continues to drive their lower cancer mortality. We identify differential lack of survival benefits from insurance coverage among immigrants as one potential structural barrier. Merely expanding insurance coverage among immigrants is unlikely to reduce their cancer mortality without ensuring equitable generosity and utility of such coverage.

## Précis

To what extent do immigrants’ insurance access and age at diagnosis shape their lower cancer mortality? Our population-based evidence suggests disparities in protective insurance coverage may undermine immigrants’ access to care and survival prospects.

## Ethics approval

The study was deemed exempt from review by the CUNY School of Public Health Institutional Review Board as it analyzed de-identified, publicly available data.

## Patient consent

Not applicable.

## Data availability

The data and the Stata code for this study are available from the corresponding author upon request.

## Data Availability

The data and the Stata code for this study are available from the corresponding author upon request

https://nhis.ipums.org/nhis/

## Supplementary Materials

**Suppl. Figure 1.**
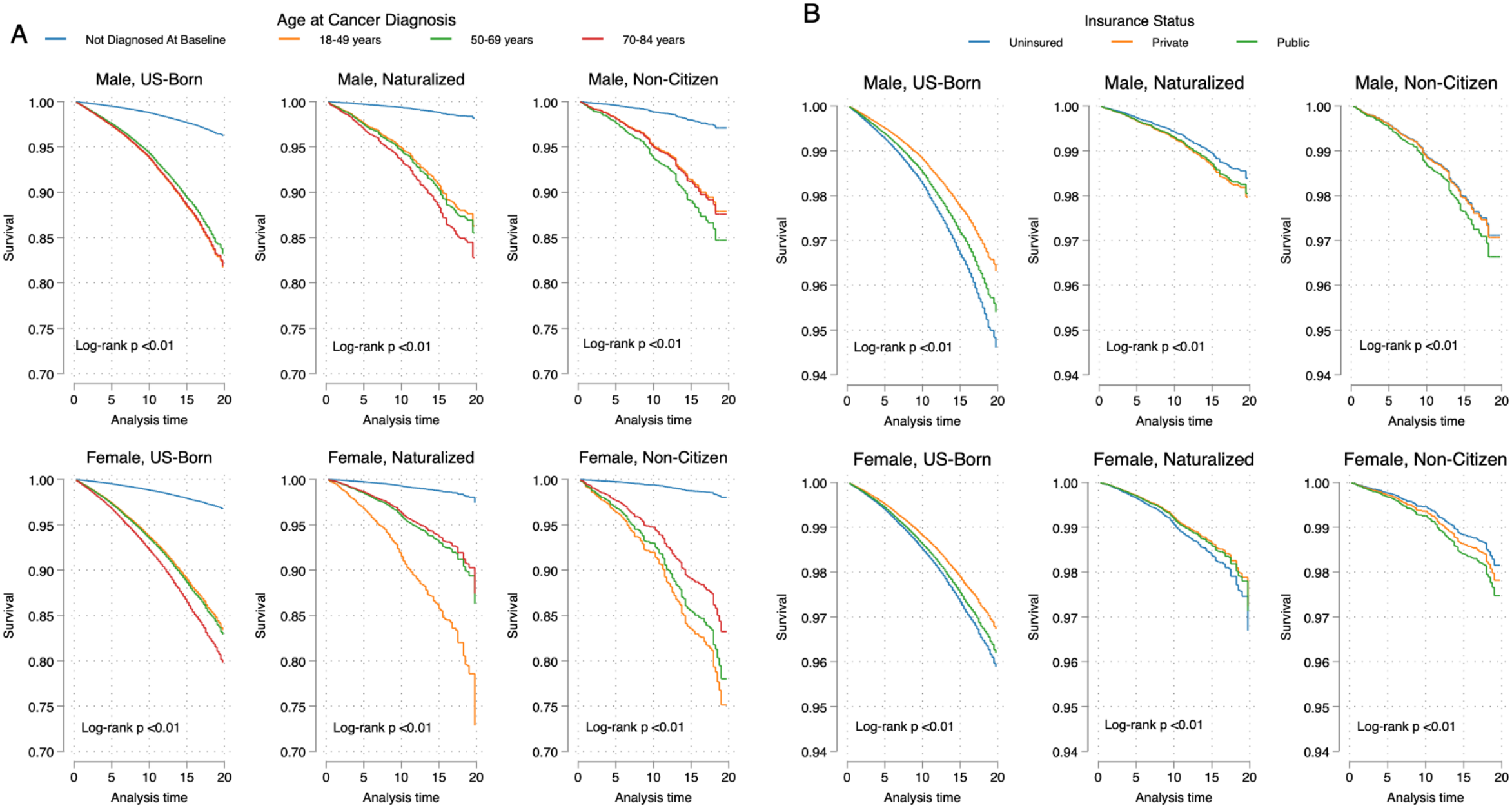
Adjusted Survival by Age at Cancer Diagnosis and Insurance Status Stratified by Sex and Immigration Status. Adjusted for demographic variables; Age, Sex, Race, Interview Language, Education level, Employment and health conditions; Diabetes, Asthma, Hypertension, Stroke, Angina Pectoris, Heart Attack, Coronary Heart Disease, Bronchitis) + Age at Cancer Diagnosis (Not diagnosed at baseline as reference) + Insurance Coverage (Uninsured as reference)

**Suppl. Table 1.**
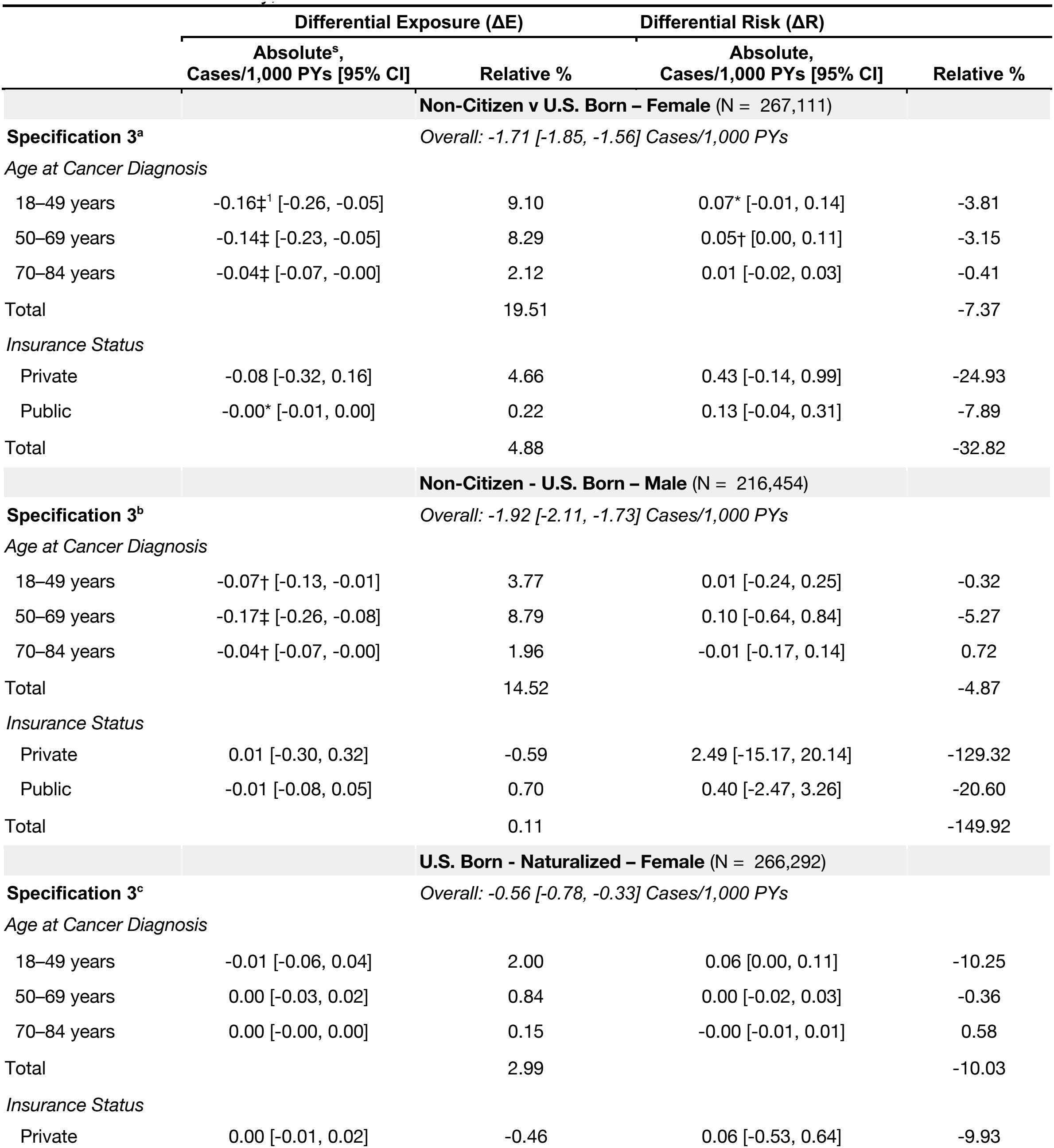
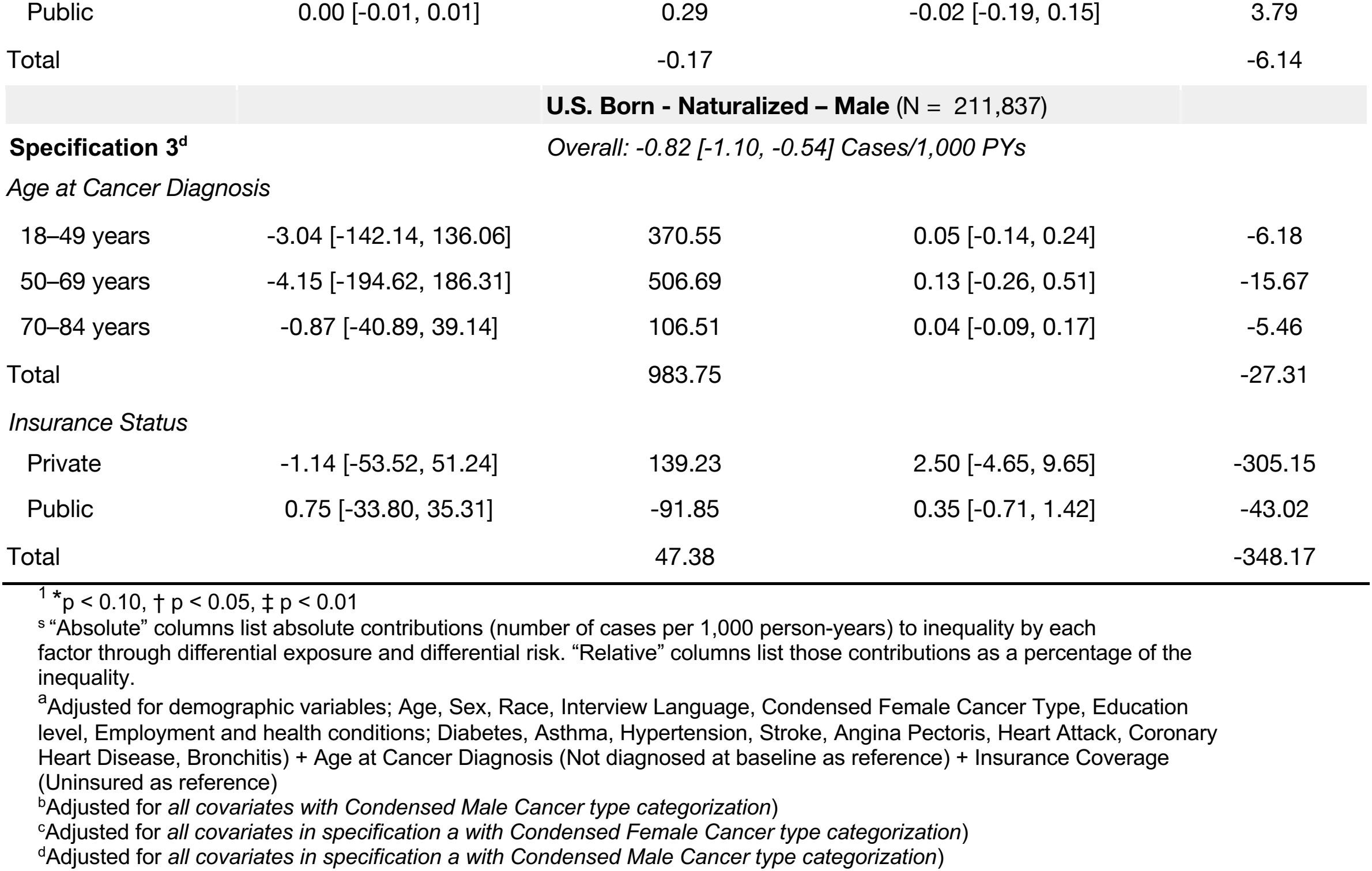
Adjusted Contributions of Age at Diagnosis and Insurance Coverage to the Observed Immigration Status Inequality in Cancer Mortality stratified by Sex, National Health Interview Survey, 2000-2018.

## CRediT Statement

|  | Abousamra | Hussein |
|---|---|---|
| Conceptualization | X | X |
| Data Curation |  | X |
| Formal analysis | X | X |
| Funding Acquisition | N/A | N/A |
| Investigation | X | X |
| Methodology | X | X |
| Project Administration |  | X |
| Resources | X | X |
| Software | X | X |
| Supervision |  | X |
| Validation | X | X |
| Visualization | X |  |
| Writing—Original Draft | X | X |
| Writing—Reviewing & Editing | X | X |

